# Assessing Completeness of Event-based Surveillance Signals and Associated Factors at Uganda’s Public Health National Emergency Operations Centre, 2025

**DOI:** 10.64898/2026.12.18.26370831

**Authors:** Albert Asiimwe, Ivan Lukabwe, Anne Loy Alupo, Bridget Magoba, Lilian Bulage, Joshua Kayiwa, Evelyn Asio, Paul Mbaka, Alex Riolexus Ario

**Affiliations:** Uganda Public Health Fellowship Program, Uganda National Institute of Public Health, Kampala, Uganda; Division of Health Information, Ministry of Health, Kampala, Uganda

**Keywords:** Event-based surveillance, early warning, data completeness, signal reporting, short message service (SMS), public health emergency operations centre, Uganda

## Abstract

**Background:** Event-based surveillance supports early detection of public health threats, but its value depends on whether signal records carry enough information for triage and verification. Volume is often read as evidence of a functional system, yet record completeness is rarely examined. We assessed the completeness of event-based surveillance signal records submitted to Uganda’s Public Health National Emergency Operations Centre (PHNEOC) during 2025 and the factors associated with it.

**Methods:** We retrospectively analysed signals logged in the national electronic Public Health Emergency Management platform between 1 January and 31 December 2025, restricted to health-related signals reporting events within Uganda. A signal was complete if it recorded the event (WHAT), location (WHERE) and timing (WHEN). We used logistic regression to identify factors associated with completeness, adjusting for reporting channel, signal type and outbreak period.

**Results:** Of 10,002 eligible signals, 58% were complete. WHAT was recorded in 94% and WHERE in 91%, but WHEN in only 67%, the component most often missing. Most arrived through the SMS 6767 line (52%) or the web-based portal (46%). Completeness was 31% for SMS against 89% for the portal (adjusted odds ratio [aOR] 30, 95% CI 26–34). Outbreak-period signals had the highest crude completeness (65%) but lower adjusted odds than those received before (aOR 2.2, 95% CI 1.8–2.8) or after it (aOR 2.5, 95% CI 2.2–2.8). Signal type was not independently associated with completeness.

**Conclusions:** Fifty-eight percent of signals received at the PHNEOC in 2025 were complete, with timing the element most often missing, particularly on the SMS platform. Structured prompts on the 6767-line, routine monitoring of completeness by channel and regular feedback to reporters could improve the completeness of event-based surveillance records.

## Background

Event-based surveillance (EBS) involves the systematic collection and assessment of information about potential public health threats from communities, health facilities, laboratories, media, and other sources. It differs from indicator-based surveillance, which relies on routine, structured reporting of predefined conditions from health facilities [1]. Information received through EBS is initially recorded as a signal, which undergoes triage and verification before being classified as an alert for risk assessment and, where warranted, investigation [2]. Effective processing of signals depends on the availability of essential information, particularly what occurred, where it occurred, and when it occurred. Incomplete documentation of these elements may limit the ability of surveillance teams to verify reported events, assess potential public health risks, and initiate appropriate follow-up actions.

To facilitate the reporting and management of public health signals, electronic surveillance platforms have increasingly been adopted in many countries. Systems such as the Surveillance Outbreak Response Management and Analysis System (SORMAS) have been introduced in several countries to strengthen surveillance and outbreak response [1, 3]. Electronic reporting also supports the timely detection, notification, and reporting capacities emphasised under the World Health Organization’s International Health Regulations [4]. However, electronic reporting alone does not guarantee that submitted records contain the information needed for public health action. Incomplete documentation, inconsistent reporting practices, and system functionality challenges continue to affect the quality and usefulness of surveillance information in African settings [5, 2, 6].

Uganda has similarly adopted multiple channels for reporting potential public health threats to the national level. These include the 6767 toll-free short message service (SMS) line, the national web-based alert portal (alerts.health.go.ug), the Electronic Integrated Disease Surveillance and Response (eIDSR) system, and reports submitted through district and regional structures [7-10]. These reporting channels support the Public Health National Emergency Operations Centre (PHNEOC), established in 2013 to coordinate the detection of and response to public health emergencies [8]. The eIDSR system was scaled up nationally between 2020 and 2022 [9], while the SMS line and web-based portal provide additional channels through which communities, health workers, and institutions can report potential public health threats directly to the national level [7, 10]. Information submitted through these different channels must be sufficiently complete to support signal verification, risk assessment, and appropriate public health action.

Previous studies in Uganda have examined the timeliness and completeness of routine aggregate reporting of epidemic-prone diseases, progress towards early detection and response targets, and barriers to surveillance implementation [7, 8, 2, 9, 11, 10, 12]. National records of public health events have also been consolidated into an electronic compendium [13]. However, limited attention has been given to the completeness of individual EBS signal records received at the national level, particularly whether each record contains the three core information elements: the reported event, its location, and its timing [13, 14]. Assessing completeness at the individual signal level could help identify documentation gaps and inform improvements in reporting practices and the quality of information available for public health decision-making. We assessed the completeness of the three core information elements in EBS signal records submitted to the PHNEOC in Uganda during 2025, identified the most frequently missing elements, and determined reporting-related and temporal factors associated with complete signal documentation.

## Methods

### Study design and setting

We conducted a retrospective cross-sectional study using secondary data on public health signals received at PHNEOC between 1 January and 31 December 2025.

Uganda operates a national event-based surveillance (EBS) system coordinated by the PHNEOC at the Ministry of Health in Kampala. Signals are received from all 146 districts through multiple reporting channels, including the 6767 toll-free short message service (SMS) line, the national web-based alert portal (alerts.health.go.ug), the eIDSR system, and institutional reporting by District Rapid Response Teams, regional Public Health Emergency Operations Centres, laboratories, health facility surveillance focal persons, and community health workers. These signals are consolidated in the Ministry of Health’s Electronic Public Health Emergency Management (ePHEM) platform, which maintains the national signal log.

### Study population and selection

The study population comprised all public health signals recorded in ePHEM during the study period. Signals were eligible if they notified a suspected disease, death, or other public health event occurring within Uganda, regardless of the reporting channel. Signals were excluded if they reported events occurring outside Uganda, consisted of newsfeeds circulated by external organisations or obtained from social media rather than notifications of new events, represented district-level updates to events already logged in the system, or were administrative communications circulated for information, including public advisories, health education messages, official memoranda, and situation-status updates.

Signals classified in ePHEM as primary, related, or update were retained because these categories form part of routine EBS reporting. Records with poor data quality, including duplicates, unknown reporting sources, blank narrative fields, and non-English submissions, were also retained to allow assessment of documentation gaps. The original selection procedures also specified retention of non-health entries, including hazards and disasters.

### Study variables and operational definitions

Throughout this manuscript, the term signal denotes the raw submission received at the PHNEOC before triage and verification, and the term alert is reserved for a signal that has been triaged and verified. Alert is otherwise retained only in the operational names of the reporting platforms, such as the national web-based alert portal.

The outcome variable was completeness of core signal information, defined as the presence of three essential elements: WHAT, WHERE, and WHEN. WHAT referred to the event being reported, including a suspected disease, death, signs and symptoms, or another public health occurrence. WHERE referred to the geographical location within Uganda where the event occurred, while WHEN referred to the timing of the reported event. A signal was considered complete when all three elements were documented and incomplete when at least one element was missing. A complete submission reads, for example, “Three children in Kasese district developed sudden onset of fever and bleeding gums on 14 March 2025”, which states the event, the location and the timing.

The WHEN element was considered present when the date of the reported event could be established from the information submitted. Reports containing an identifiable calendar date, with or without a specific time, were classified as having complete timing information. Relative expressions such as “yesterday” or “this morning” were accepted when they could be resolved to a calendar date using the signal receipt date. Expressions such as “recently”, “some days back”, or an isolated weekday without sufficient information to establish a date were classified as missing timing information. For non-English submissions, each element was assessed according to whether the relevant information could be identified from the entry.

The explanatory variables were signal source, signal type, and reporting period relative to Uganda’s 2025 Sudan virus disease outbreak. Signal source referred to the reporting channel or structure through which the signal was received, as recorded in ePHEM. Sources included SMS 6767, the national web-based alert portal, District Rapid Response Teams, regional Public Health Emergency Operations Centres, laboratories, Healthcare Facility EBS, Community-Based Surveillance, Open-Source Media, Cross-Border Surveillance, and District Disaster Management Committees. Laboratory reports from national, subnational, and facility-attached laboratories were combined into one category. Healthcare Facility EBS included reports from health facility surveillance focal persons, while Community-Based Surveillance included reports from community health workers, particularly Village Health Team members. Open-Source Media represented events identified through media monitoring, whereas Cross-Border Surveillance included reports from designated points of entry and border districts. Sources contributing fewer than ten signals were grouped under Other sources for analysis.

Signal type was based on the classification recorded in ePHEM. Primary signals represented initial notifications of events not previously recorded in the system. Related signals were separate reports subsequently linked to an existing event, while update signals provided additional information on previously reported events.

Reporting period was categorised as before, during, or after Uganda’s 2025 Sudan virus disease outbreak, which was declared on 30 January 2025 and declared over on 26 April 2025. Classification was based on the date the signal was received and recorded in ePHEM. This variable was distinct from the WHEN element used to assess completeness, which represented the timing of the event as reported in the signal.

### Data abstraction and management

Signal records were exported from ePHEM into Microsoft Excel. For each record, we extracted the narrative text, reporting channel, signal type, and date of receipt. Two reviewers independently examined each narrative and assessed the presence or absence of WHAT, WHERE, and WHEN using the predefined operational definitions. Disagreements were resolved through discussion.

Microsoft Excel was used to organise the extracted data, generate completeness indicators, and summarise reporting characteristics. The cleaned and coded dataset was subsequently exported to Stata version 17 for statistical analysis.

### Data analysis

We conducted descriptive and inferential analyses using Microsoft Excel and Stata version

17. Categorical variables were summarised using frequencies and proportions, while monthly signal volume was summarised using the median and interquartile range because of its skewed distribution. Overall signal completeness was calculated as the proportion of records containing all three core information elements. Completeness was also assessed separately for WHAT, WHERE, and WHEN to identify the most frequently missing element. Completeness was further summarised by signal source, signal type, and outbreak period.

Univariable and multivariable logistic regression analyses were conducted to identify factors associated with complete signal documentation, with the individual signal as the unit of analysis. The outcome was binary, with signals classified as complete when all three core elements were present and incomplete when at least one element was missing. All explanatory variables were first examined in univariable models, and the multivariable model then adjusted simultaneously for signal source, signal type and outbreak period. Signal source was entered as a categorical variable with the highest-volume channel, SMS 6767, as the reference category. Signal type was entered with primary signals, the largest group, as the reference category, to examine whether later reporting iterations carried higher missingness than initial entries. Outbreak period was entered to control for the surge in reporting that accompanied the outbreak response, with the outbreak period itself, which carried the largest number of signals, as the reference category. Monthly reporting volume was not included as an additional explanatory variable because it increased substantially during the outbreak response and was therefore closely related to the outbreak period already in the model, so its effect on completeness independent of the outbreak period could not be separately estimated.

The multivariable logistic regression model was specified as:

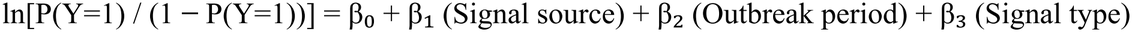

where P(Y=1) is the probability that a signal was complete; β_0_ is the intercept, the log-odds of completeness for a signal in the reference category of every variable; and β_1_, β_2_ and β_3_ are the vectors of regression coefficients for signal source, outbreak period and signal type respectively, each estimated relative to its own reference category. Exponentiating a coefficient gives the adjusted odds ratio for that category.

Associations were expressed as crude and adjusted odds ratios with corresponding 95% confidence intervals. Statistical significance was assessed at p < 0.05.

### Ethical considerations

This study analysed routinely collected, de-identified secondary surveillance data held on the Ministry of Health ePHEM platform. Permission to access and analyse the data was granted by the Ministry of Health authorities responsible for the platform. No personal identifiers of reporters or affected individuals were extracted, and no direct contact was made with individuals named in signal narratives. Data were accessed only by authorised study team members, stored on password-protected institutional computers, and reported only in aggregate form so that no individual signal or reporter can be identified.

## Results

### Characteristics and distribution of signals received at the Public Health National Emergency Operations Centre, Uganda, January–December 2025

In 2025, a total of 10,772 signals from all reporting channels were received at the PHNEOC and consolidated in ePHEM. After applying the inclusion and exclusion criteria described above, 770 (7.2%) signals met one or more exclusion criteria and 10,002 (93%) were retained for analysis (Fig 1).

**Fig 1:**
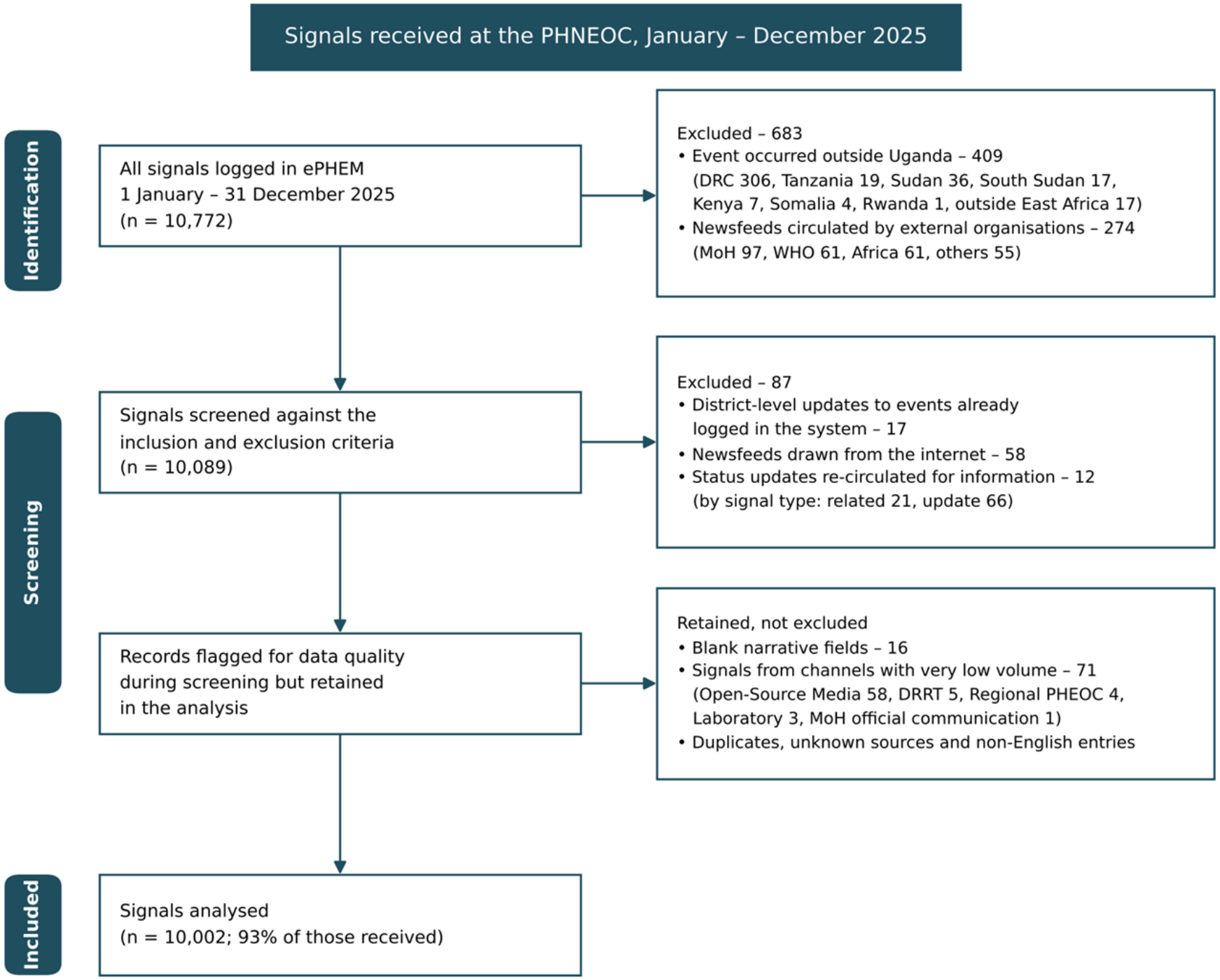
Selection of event-based surveillance signals received at the Public Health National Emergency Operations Centre, Uganda, January–December 2025

### Distribution of signals by reporting source, signal type and month, Public Health National Emergency Operations Centre, Uganda, January–December 2025

Reporting was dominated by two channels. SMS 6767 was the largest contributor, accounting for 52% (n=5,148) of all analysed signals, followed closely by the national web-based alert portal at 46% (n=4,647). Together, these two channels accounted for 98% of all signals. All remaining institutional channels combined contributed 2.0% (n=207), the largest of which were the District Rapid Response Team (n=64) and Laboratory (n=61), each accounting for 0.64% and 0.61% of signals respectively; Community-Based Surveillance, Cross-Border Surveillance and the District Disaster Management Committee each contributed fewer than five signals over the entire year (Table 1).

**Table 1:** Signal source by signal type among event-based surveillance signals received at the Public Health National Emergency Operations Centre, Uganda, January–December 2025 (n=10,002)

| Signal Title | Primary n (%) | Related n (%) | Update n (%) | Total n (%) |
|---|---|---|---|---|
| alerts.health.go.ug | 4,647 (100.0) | 0 (0.0) | 0 (0.0) | 4,647 (46.5) |
| SMS 6767 | 4,260 (82.8) | 614 (11.9) | 274 (5.3) | 5,148 (51.5) |
| Laboratory | 60 (98.4) | 0 (0.0) | 1 (1.6) | 61 (0.6) |
| District Rapid Response Team (DRRT) | 55 (85.9) | 6 (9.4) | 3 (4.7) | 64 (0.6) |
| Open-Source Media | 42 (77.8) | 0 (0.0) | 12 (22.2) | 54 (0.5) |
| Regional PHEOC | 12 (75.0) | 0 (0.0) | 4 (25.0) | 16 (0.2) |
| Healthcare Facility EBS | 3 (60.0) | 1 (20.0) | 1 (20.0) | 5 (0.0) |
| Other sources | 2 (66.7) | 0 (0.0) | 1 (33.3) | 3 (0.0) |
| Community Based Surveillance (CBS) | 2 (100.0) | 0 (0.0) | 0 (0.0) | 2 (0.0) |
| Cross-Border Surveillance | 1 (100.0) | 0 (0.0) | 0 (0.0) | 1 (0.0) |
| District Disaster Management Committee (DDMC) | 1 (100.0) | 0 (0.0) | 0 (0.0) | 1 (0.0) |
| Grand Total | 9,085 (90.8) | 621 (6.2) | 296 (3.0) | 10,002 (100.0) |

\*Public Health Emergency Operation Centres (PHEOC)

Most signals were classified as primary (90.8%; n=9,085), reflecting the predominance of initial event notifications in the dataset. Related signals comprised 6.2% (n=621) and update signals 3.0% (n=296).

The temporal distribution of the 10,002 analysed signals showed marked month-to-month variability (Figure 2). Reporting peaked in February, which accounted for 27% (n=2,695) of all analysed signals, followed by March at 22% (n=2,155). Together these two months carried 49% of the year’s signals, and both fell within the Sudan virus disease outbreak period. Volume then fell away over the remainder of the year, apart from a slight rise in July, to the lowest monthly total in December, at 0.43% (n=43). The median monthly volume was 624 signals (IQR 160–1,056).

**Figure 2:**
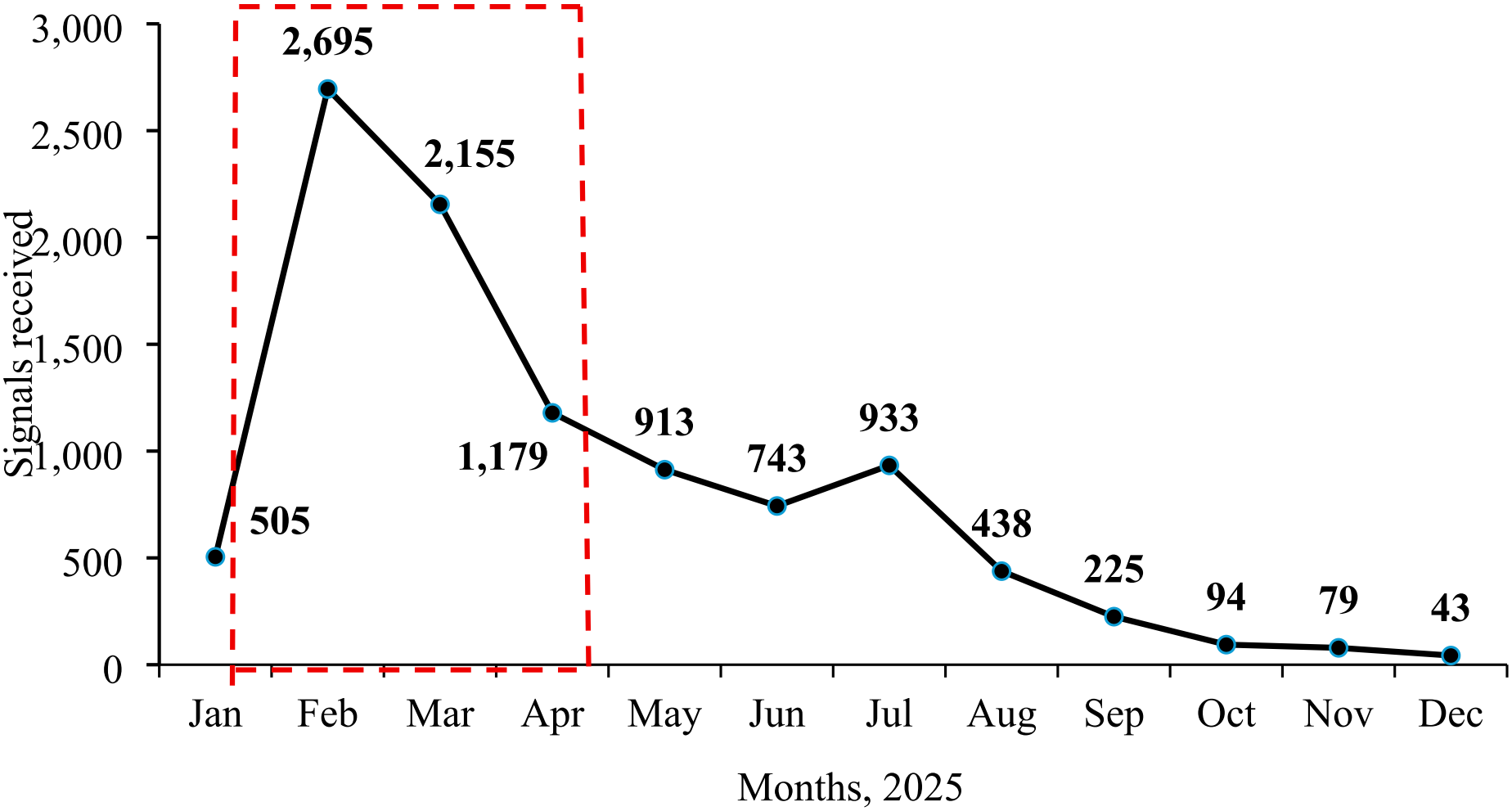
Monthly distribution of event-based surveillance signals received at the Public Health National Emergency Operations Centre, Uganda, January–December 2025 (n=10,002) 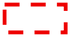 Sudan virus disease (SVD) outbreak period.

### Overall and component-specific signal completeness, Public Health National Emergency Operations Centre, Uganda, January–December 2025

Across all 10,002 signals, 58% (n=5,825) contained all three core elements. WHAT was present in 94% (n=9,402) of signals and WHERE in 91% (n=9,110), while WHEN was present in only 67% (n=6,694). Timing was therefore the component most frequently missing, absent from 33% (n=3,308) of all signals analysed.

### Signal completeness by reporting source, signal type and outbreak period, Public Health National Emergency Operations Centre, Uganda, January–December 2025

Completeness varied markedly across reporting channels. The national web-based alert portal recorded the highest overall completeness, at 89% (n=4,147), followed by regional PHEOC at 81% (n=13), the District Rapid Response Team at 53% (n=34) and Community-Based Surveillance at 50% (n=1), although the latter three rest on small denominators. Although SMS 6767 contributed the largest proportion of reporting volume (n=5,148), its records showed substantial structural gaps, with an overall completeness of 31% (n=1,614). The two dominant channels failed on different components: SMS 6767 recorded WHAT in 98% (n=5,038) of its submissions but WHEN in only 38% (n=1,978), whereas the web portal recorded WHERE and WHEN in almost every record (greater than 99%) but WHAT in 90% (n=4,173). The lowest overall completeness was recorded by Laboratory, at 6.6% (n=4 of 61), which stated WHAT in 95% of its records but WHERE in only 15% and WHEN in 12% (Table 2).

**Table 2:**
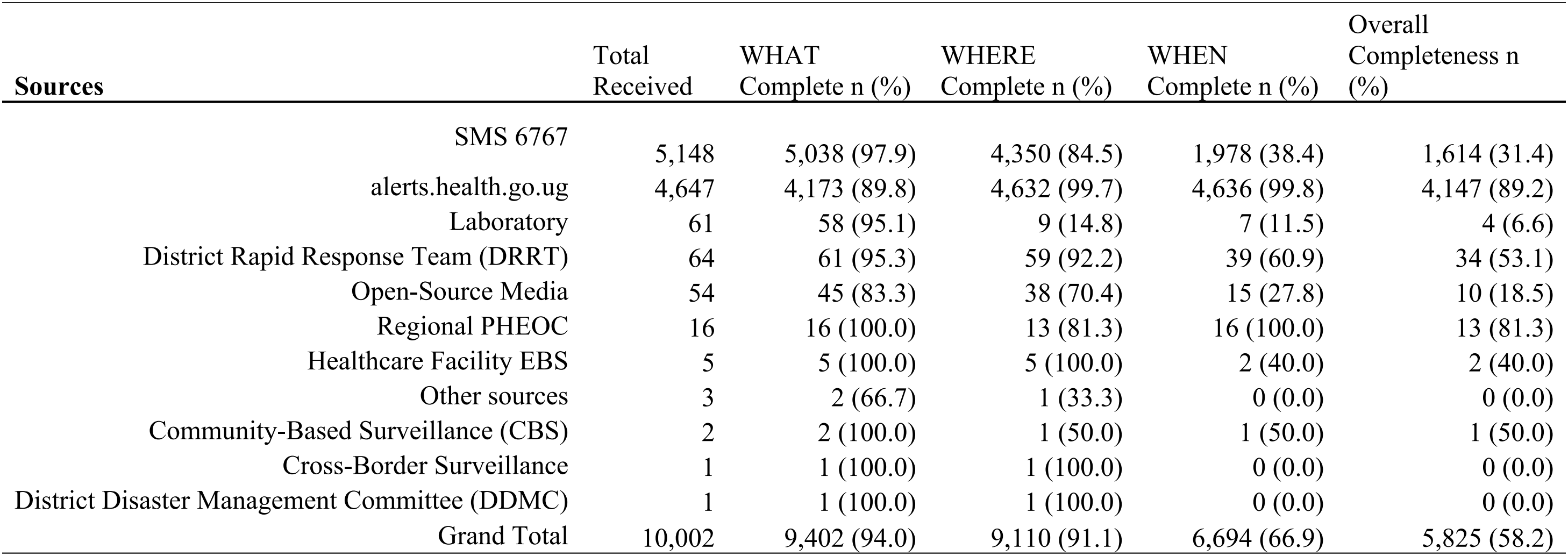
Component-specific and overall completeness of event-based surveillance signals by reporting source, Public Health National Emergency Operations Centre, Uganda, January–December 2025 (n=10,002)

### Factors associated with signal completeness, Public Health National Emergency Operations Centre, Uganda, January–December 2025

Completeness differed substantially by signal source. Relative to SMS 6767, the reference category, signals submitted through the national web-based alert portal had markedly higher odds of completeness (adjusted odds ratio [aOR] 30, 95% CI 26–34, p < 0.001), as did those from regional PHEOC (aOR 7.2, 95% CI 2.0–25, p = 0.002) and the District Rapid Response Team (aOR 2.4, 95% CI 1.4–4.0, p = 0.001). Open-Source Media had lower odds of completeness than SMS 6767 (aOR 0.48, 95% CI 0.24–0.96, p = 0.038), as did Laboratory (aOR 0.14, 95% CI 0.05–0.40, p < 0.001). Healthcare Facility EBS (aOR 2.2, 95% CI 0.36–14) and other sources (aOR 0.57, 95% CI 0.07–4.8) did not reach statistical significance, reflecting small numbers and wide confidence intervals (Table 3).

**Table 3:** Univariable and multivariable logistic regression of factors associated with completeness of event-based surveillance signals received at the Public Health National Emergency Operations Centre, Uganda, January–December 2025 (n=10,002)

| Potential Predictor | Total Signals (N) | Completed n (%) | Crude Odds Ratio (cOR) [95% CI] | Adjusted Odds Ratio (aOR) [95% CI] | p-value (aOR) |
|---|---|---|---|---|---|
| **Signal Source** |  |  |  |  |  |
| alerts.health.go.ug | 4,647 | 89.2% | 18.16 [16.27–20.27] | 29.81 [26.00–34.18] | <0.001 |
| SMS 6767 | 5,148 | 31.4% | 1.00 [Ref] | 1.00 [Ref] | – |
| District Rapid Response Team (DRRT) | 64 | 53.1% | 2.48 [1.51–4.07] | 2.39 [1.44–3.96] | 0.001 |
| Regional PHEOC | 16 | 81.3% | 9.49 [2.70–33.34] | 7.18 [2.04–25.28] | 0.002 |
| Open-Source Media | 54 | 18.5% | 0.50 [0.25–0.99] | 0.48 [0.24–0.96] | 0.038 |
| Healthcare Facility EBS | 5 | 40.0% | 1.46 [0.24–8.74] | 2.20 [0.36–13.59] | 0.397 |
| Laboratory | 61 | 6.6% | 0.15 [0.06–0.42] | 0.14 [0.05–0.40] | <0.001 |
| Other Sources | 7 | 14.3% | 0.36 [0.04–3.03] | 0.57 [0.07–4.80] | 0.601 |
| **Signal Type** |  |  |  |  |  |
| Primary | 9,085 | 60.7% | 1.00 [Ref] | 1.00 [Ref] | – |
| Related | 621 | 35.3% | 0.35 [0.30–0.42] | 1.07 [0.89–1.28] | 0.476 |
| Update | 296 | 30.1% | 0.28 [0.22–0.36] | 0.92 [0.70–1.20] | 0.531 |
| **Sudan Virus Disease Period** |  |  |  |  |  |
| Before Sudan Virus Disease | 459 | 44.4% | 0.43 [0.35–0.52] | 2.21 [1.76–2.77] | <0.001 |
| During Sudan Virus Disease | 5,964 | 65.3% | 1.00 [Ref] | 1.00 [Ref] | – |
| After Sudan Virus Disease | 3,579 | 48.3% | 0.50 [0.46–0.54] | 2.46 [2.17–2.79] | <0.001 |

\*Other sources (n=7) comprised Community-Based Surveillance (n=2), Cross-Border Surveillance (n=1), the District Disaster Management Committee (n=1) and three unclassified sources, which are listed separately in Tables 2 and 3.

Primary signals, the largest group (n=9,085), served as the reference category and had the highest crude completeness at 61%. Related signals (n=621) had a crude completeness of 35% and update signals (n=296) of 30%. In univariable analysis both groups had lower odds of completeness (crude odds ratio [cOR] 0.35, 95% CI 0.30–0.42 and cOR 0.28, 95% CI 0.22–0.36 respectively), but these associations were attenuated after adjustment (aOR 1.1, 95% CI 0.89–1.3, p = 0.476 and aOR 0.92, 95% CI 0.70–1.2, p = 0.531). Signal type was therefore not independently associated with completeness.

The Sudan virus disease outbreak period carried the largest number of signals (n=5,964) and was set as the reference category. It also recorded the highest crude completeness, at 65%, against 44% in the period before the outbreak (cOR 0.43, 95% CI 0.35–0.52) and 48% in the period after it (cOR 0.50, 95% CI 0.46–0.54). After adjustment for signal source and signal type, this ordering reversed: signals received before the outbreak (aOR 2.2, 95% CI 1.8–2.8, p < 0.001) and after it (aOR 2.5, 95% CI 2.2–2.8, p < 0.001) both had higher odds of completeness than those received during it. The reversal reflects the reporting channels in use at each period: two-thirds of signals received during the outbreak arrived through the web portal (66%; n=3,955), compared with 14% (n=65) before and 18% (n=627) after, so the outbreak period appeared more complete overall while each channel performed less well within it.

## Discussion

In this analysis of EBS signals received at Uganda’s PHNEOC in 2025, 58% of included signals contained all three core information elements: WHAT, WHERE, and WHEN. Timing was the most frequently missing element, absent from approximately one-third of signals, compared with fewer than one in ten for the reported event and its location. Completeness varied substantially by reporting channel and reporting period. These findings highlight important gaps in the documentation of information needed to support signal verification, risk assessment, and subsequent public health action.

The high proportion of signals missing timing information is particularly important because establishing when an event occurred is necessary for understanding its progression and assessing the urgency of follow-up. Unlike the event and its location, which may be naturally included when a person describes a suspected public health threat, the date of occurrence may require additional prompting. Reporters may also be uncertain whether to provide the date of symptom onset, event detection, or notification, particularly when the exact onset date is unknown. Although these explanations were not directly assessed, they suggest that reporting instructions may need to specify which date should be provided. Timing information is also relevant to evaluating detection and response performance against established surveillance targets [15]. However, this study assessed the presence of timing information rather than the timeliness of surveillance actions.

Similar concerns about documentation completeness have been reported in other EBS settings. An evaluation of Nigeria’s national EBS system identified gaps in the recording of key event information despite substantial reporting activity [16]. A systematic review of facility- and community-based EBS systems in low- and middle-income countries also highlighted the importance of sufficient information for signal verification and follow-up [17]. Our findings add to this evidence by identifying the specific information element most frequently missing from individual signal records and demonstrating substantial differences in completeness between reporting channels.

Reporting channel was strongly associated with signal completeness. Signals submitted through the national web-based portal had substantially higher odds of complete documentation than those received through the 6767 short message service (SMS) line. Overall completeness was 89% for the web-based portal compared with 31% for SMS. A possible explanation is the difference in reporting formats. The web-based portal uses structured fields and submission requirements, whereas SMS relies on free-text messages that may omit essential details. However, this study did not directly assess the effect of these reporting features, and the observed association cannot establish that structured reporting caused higher completeness.

The findings are consistent with evidence from other settings suggesting that structured electronic reporting can improve documentation. In the Netherlands, implementation of an internet-based infectious disease notification system was associated with improvements in reporting timeliness and field completeness [18]. Similarly, a study involving 50 health facilities in Rwanda identified automated prompts and field-validation mechanisms among factors associated with data quality [19]. These findings suggest that the design of reporting interfaces may influence the completeness of submitted information. Nevertheless, Uganda’s

SMS channel remains important because it provides an accessible means for communities and frontline reporters to notify suspected public health threats. Improvements to this channel should therefore seek to strengthen documentation without creating additional barriers to reporting.

Signal type was associated with completeness in the univariable analysis, with related and update signals appearing less complete than primary signals. However, these associations were attenuated after adjustment for reporting source and outbreak period. This suggests that differences in the distribution of reporting channels and periods may partly explain the crude associations. The findings should also be interpreted in light of how follow-up information is recorded. Related and update signals may provide additional information about events already documented in the system and may not necessarily repeat all details contained in the original notification. Consequently, lower completeness of individual follow-up records does not always indicate that information about the underlying event was unavailable to surveillance teams. This distinction is important when interpreting completeness across signal types.

Completeness also varied across reporting periods. Signals received during Uganda’s 2025 Sudan virus disease outbreak had higher crude completeness than those received before or after the outbreak. However, after adjustment for reporting source and signal type, the association reversed, with lower adjusted odds of completeness during the outbreak period. This difference may reflect changes in the distribution of reporting channels. Approximately two-thirds of signals received during the outbreak were submitted through the structured web-based portal, compared with fewer than one-fifth during the periods before and after the outbreak. The greater contribution of a channel with relatively high completeness may therefore have influenced the overall completeness observed during the outbreak. These findings demonstrate the importance of considering reporting-source composition when comparing surveillance indicators across periods. Although reporting volume increased substantially during the outbreak, its independent association with completeness could not be determined because reporting volume was closely related to the outbreak period.

Taken together, the findings suggest that improvements in signal completeness should prioritise the reporting channels and information elements contributing most to documentation gaps. The concentration of missing timing information, particularly among SMS submissions, identifies a potential opportunity to improve the reporting process.

Introducing guided SMS prompts that request the event, location, and date of occurrence could help reporters provide the required details. However, this approach should be evaluated before wider implementation to determine whether it improves completeness without discouraging reporting or reducing the accessibility of the SMS service.

The findings also highlight the value of monitoring completeness by reporting channel rather than relying solely on national aggregate indicators. Changes in the distribution of reporting sources can influence overall completeness even when documentation practices within individual channels have not improved. Routine monitoring of the three core information elements could help identify recurring documentation gaps, guide targeted feedback to reporters, and support improvements in reporting procedures. Such monitoring would complement existing surveillance performance assessments by examining the quality of information available at the point of signal receipt.

### Study limitations

This study analysed a large national dataset of routinely reported EBS signals and assessed completeness using consistent definitions of three core information elements. However, several limitations should be considered. First, the analysis relied on secondary data recorded in ePHEM and could not assess events that were never reported or signals that were received but not entered into the system. Second, completeness was assessed based on the presence of WHAT, WHERE, and WHEN rather than the accuracy, specificity, or usefulness of the information provided. A record containing all three elements was therefore not necessarily accurate or sufficient for successful verification.

Third, the study did not assess whether incomplete documentation resulted in delayed verification, risk assessment, or response. The potential operational consequences of missing information should therefore be interpreted as implications rather than effects demonstrated by this analysis. Fourth, the same completeness criteria were applied to primary, related, and update signals, although follow-up submissions may not have been expected to repeat information already documented in the original event record. This may have influenced comparisons across signal types.

Fifth, duplicate submissions were retained to reflect documentation completeness among records received at the PHNEOC. Consequently, events reported more than once contributed to multiple observations, and these records may not have been statistically independent. Several reporting channels also contributed small numbers of signals, limiting the precision of some estimates. Finally, the analysis covered one calendar year, during which the Sudan virus disease outbreak substantially influenced reporting patterns. The findings may therefore not reflect reporting practices during other years or outbreak conditions. The close relationship between reporting volume and outbreak period also limited assessment of their independent associations with completeness.

### Conclusions

Fifty-eight percent of the EBS signals received at the PHNEOC in Uganda during 2025 contained all three core information elements. Timing was the most frequently missing element, absent from a third of signals, and completeness differed substantially by reporting channel, with higher completeness through the structured web-based portal (89%) than the 6767 SMS line (31%). Signal type was not independently associated with completeness after adjustment, while differences across reporting periods were influenced by changes in reporting-source composition. These findings highlight the need to strengthen documentation of event timing, particularly through high-volume reporting channels, and to routinely monitor completeness at the individual signal level.

## Recommendations

The Ministry of Health should consider introducing guided reporting prompts through the 6767 SMS line to encourage reporters to provide the event, location, and date of occurrence. The proposed approach should be piloted and evaluated to determine whether it improves completeness without reducing reporting volume or creating barriers for community reporters.

Completeness of WHAT, WHERE, and WHEN should be routinely monitored by reporting channel within ePHEM. Where technically feasible, automated checks could identify incomplete submissions and prompt timely follow-up with reporters. Regular feedback should also be provided to reporting teams, particularly those contributing large numbers of signals, to address frequently missing information and clarify reporting requirements.

Further research should assess whether incomplete signal documentation affects verification, risk assessment, and response timeliness. Studies should also evaluate the effectiveness and acceptability of structured SMS reporting and examine the accuracy and usefulness of submitted information in addition to its completeness.

## Data Availability

data will be available on request

## Abbreviations

aOR: adjusted odds ratio
CBS: Community-Based Surveillance
CI: confidence interval
cOR: crude odds ratio
DDMC: District Disaster Management Committee
DRRT: District Rapid Response Team
EBS: event-based surveillance
eIDSR: Electronic Integrated Disease Surveillance and Response
ePHEM: Electronic Public Health Emergency Management
IQR: interquartile range
PHEOC: Public Health Emergency Operations Centre
PHNEOC: Public Health National Emergency Operations Centre
SMS: short message service
SORMAS: Surveillance Outbreak Response Management and Analysis System
SVD: Sudan virus disease

## Declarations

### Ethics approval and consent to participate

This analysis used routinely collected, de-identified secondary surveillance data held on the Ministry of Health ePHEM platform. The Ministry of Health, which holds the mandate for public health surveillance in Uganda, granted permission to access and analyse these data. The primary intent of the analysis was to improve public health practice and disease surveillance, specifically the completeness of the information used for signal triage, verification and response; it was therefore conducted as part of routine public health surveillance activities and not as research involving human participants. No personal identifiers of reporters or of individuals named in signal narratives were extracted, and no contact was made with any individual. The abstracted data were stored on password-protected computers accessible only to the study team.

### Consent for publication

Not applicable.

### Availability of data and materials

The data analysed in this study were obtained from routine national surveillance records held by the Public Health National Emergency Operations Centre, Ministry of Health, Uganda, and are not publicly available. However, the data may be made available upon reasonable request to the corresponding author, subject to approval from the Public Health National Emergency Operations Centre, Ministry of Health, Uganda.

### Authors’ contributions

AA conceived the study, led the data collection, analysis and interpretation, and wrote the first draft of the manuscript. JK, ALA and BM reviewed the draft and contributed important intellectual input through several rounds of revision. IL, LB, EA, PM and ARA reviewed the manuscript and provided feedback to strengthen its intellectual content and scientific integrity. All authors read and approved the final manuscript.

## Acknowledgements

The authors acknowledge the staff of the Public Health National Emergency Operations Centre, Ministry of Health, Uganda, for maintaining the ePHEM platform and facilitating access to surveillance records. The authors also thank the Uganda Public Health Fellowship Program, Uganda National Institute of Public Health, for its mentorship and technical support, and the Korea Foundation for International Healthcare (KOFIH) for supporting the Health Informatics Track during 2025–2026.

